# Risk Profiles and Outcomes of Single Islet Autoantibody Reversion, Persistence, and Progression in the TrialNet Pathway to Prevention Study

**DOI:** 10.64898/2026.12.18.26370892

**Authors:** Heba M Ismail, David D Cuthbertson, Maria Redondo, Emily K Sims, Mark Atkinson, Jay Sosenko, Laura Jacobsen, Ingrid Libman, Jeffrey Krischer, Brandon Nathan, Kevan Herold, Cate Speake

## Abstract

**Aims/hypothesis:** We aimed to characterize individuals with confirmed single islet autoantibody positivity (SAB+) who subsequently revert to autoantibody negativity, identify factors associated with persistence of SAB+, and determine predictors of progression to confirmed multiple autoantibody positivity (MAB+) and stage 3 type 1 diabetes among individuals with persistent SAB+.

**Methods:** We analyzed 2781 relatives of individuals with type 1 diabetes enrolled in the TrialNet Pathway to Prevention study who had confirmed positivity for the same single islet autoantibody on two consecutive tests. Participants were classified as SAB reverters (n=264) or maintainers (n=2517). Demographic characteristics, autoantibody type and titer, HLA risk alleles, type 1 diabetes genetic risk scores (T1D GRS2), metabolic measures and longitudinal progression to confirmed MAB+ and stage 3 type 1 diabetes were evaluated using logistic and Cox regression models.

**Results:** Compared with maintainers, SAB+ reverters were younger and had lower autoantibody titers and T1D GRS2. GADA titer was the only independent predictor of SAB+ persistence in multivariable analysis (OR 1.015 [95% CI 1.006, 1.024], p=0.0007). Only 2/264 reverters progressed to confirmed MAB+, and none progressed to stage 3 type 1 diabetes, compared with 207 and 86 SAB+ maintainers, respectively. Among maintainers, progression to confirmed MAB+ was associated with younger age, higher GADA titer and greater genetic susceptibility in adjusted individual-predictor models; however, no individual variable remained independently associated in the multivariable model, which nevertheless demonstrated good discrimination (c-statistic 0.831). In contrast, in multivariate models, progression to stage 3 type 1 diabetes was independently associated with T1D GRS2 (HR 1.42 [95% CI 1.19, 1.70]), HbA1c (HR 8.21 [3.12, 21.62]) and Index60 (HR 2.73 [1.84, 4.05]; all p<0.001). A model excluding GADA retained similar discrimination for stage 3 type 1 diabetes (c-statistic 0.817; 5-year AUC 0.812).

**Conclusions/interpretation:** Reversion of confirmed SAB+ identifies a group with very low risk of progression, whereas persistent SAB+ encompasses heterogeneous trajectories. GADA titer was the strongest independent marker distinguishing SAB+ persistence from reversion. Among SAB+ maintainers, progression to confirmed MAB+ appeared multifactorial, whereas progression to stage 3 type 1 diabetes was more clearly associated with genetic susceptibility and metabolic dysfunction. These findings support incorporating longitudinal autoantibody status, quantitative autoantibody measures, genetic risk and metabolic markers into risk stratification of individuals with single islet autoantibody positivity and has implications for identifying those at higher risk among SAB+ individuals.

**Research in context:** *What is already known about this subject?:*

- Single islet autoantibody positivity carries lower stage 3 type 1 diabetes risk than multiple-autoantibody positivity.
- Single-autoantibody positivity can revert, particularly in younger individuals, and reversion is associated with lower progression risk.
- Markers separating reversion, persistence, multiple-autoantibody conversion and stage 3 progression remain limited.

*What is the key question?:*

- Which clinical, autoantibody, genetic and metabolic features distinguish reversion from persistence and predict progression to multiple autoantibodies or stage 3 type 1 diabetes after confirmed single-autoantibody positivity?

*What are the new findings?:*

- Only 2 of 264 confirmed reverters developed confirmed multiple autoantibodies, and none developed stage 3 type 1 diabetes.
- Quantitative GADA titer was the strongest independent marker of persistent single-autoantibody positivity.
- Among maintainers, progression to confirmed multiple-autoantibody positivity appeared multifactorial, whereas stage 3 progression was independently associated with T1D GRS2, HbA1c and Index60; only a minority had prior confirmed multiple-autoantibody positivity.

*How might this impact on clinical practice in the foreseeable future?:*

- Combining longitudinal autoantibody status and titer with genetic and metabolic measures could personalize monitoring, support less intensive surveillance after confirmed reversion, and identify persistent single-autoantibody-positive individuals needing closer metabolic follow-up or prevention-trial consideration.

## Introduction

While nearly all individuals with multiple islet autoantibodies (MAB+) will eventually develop stage 3 type 1 diabetes, single autoantibody positive (SAB+) individuals develop stage 3 type 1 diabetes at a lower rate and have a lifetime risk approaching 15%.^1, 2^ Classifying those SAB+ individuals who will eventually progress from those who will not remains an immunologic and clinical challenge. Previous findings in the Finnish Type 1 Diabetes Prediction and Prevention (DIPP) and Diabetes Autoimmunity Study in the Young (DAISY) studies showed that among individuals who test positive at a single point in time, ∼50% of SAB+ either do not have the result confirmed or test negative within two years.^3, 4^ In >3000 TrialNet Pathway to Prevention (TNPTP) participants, confirmed reversion of multiple autoantibody status (MAB+) to single autoantibody status was associated with reduced risk of progression to stage 3 clinical type 1 diabetes to approximately the same rate of progression as observed among single antibody positive individuals in the same cohort.^5^ Lastly, among those genetically at risk followed in The Environmental Determinants of Diabetes in the Young (TEDDY) study^1^, reversion was also highest among SAB+ individuals, although also seen in MAB+, and was associated with a reduced rate of progression to stage 3 type 1 diabetes.

Understanding both reversion and persistence of early islet autoimmunity is essential for refining risk stratification and identifying biologically distinct pathways to disease progression. Identifying the features of progression and reversion to type 1 diabetes may further our understanding of disease heterogeneity. Our main objective in this analysis was to characterize SAB+ individuals who revert vs have persistent autoantibody positivity and define their risk of progression to MAB+ and stage 3 type 1 diabetes. We evaluated clinical parameters including autoantibody (Ab) titers, genetic risk, and metabolic indices that may distinguish SAB maintainers who progress in contrast to those who revert. Accordingly, in addition to characterizing SAB reversion, we examined predictors of Ab persistence, progression to MAB+, and progression to stage 3 type 1 diabetes among SAB maintainers.

## Methods

TNPTP is an observational ongoing study (clinicaltrials.gov NCT00097292)^6^ that screens relatives of individuals with type 1 diabetes for autoantibody positivity. At enrollment, TNPTP participants were between the ages of 2 and 45 years and either had a first-degree relative with T1D or between the ages of 2 and 20 years with a second- or third-degree relative with T1D.

In this dataset (data freeze October 31, 2024), there were a total of 12044 relatives who were either SAB+ or MAB+ at least once. Of those, 8966 confirmed positive (either single or multiple for the same antibody) at consecutive testing after their first positive sample, with 2781 confirmed SAB+. SAB+ maintainers were those who confirmed positive a third time for the same SAB after 2 confirmed consecutive positive samples. SAB- reverters were confirmed SAB+ for the same autoantibody on 2 consecutive tests and subsequently were defined as reverting to negative for all Ab on 2 consecutive visits. We classified the 2781 with confirmed SAB+ into reverters or maintainers based on these definitions. Figure 1 shows a consort diagram of individuals who reverted vs. maintained SAB status.

**Figure 1.**
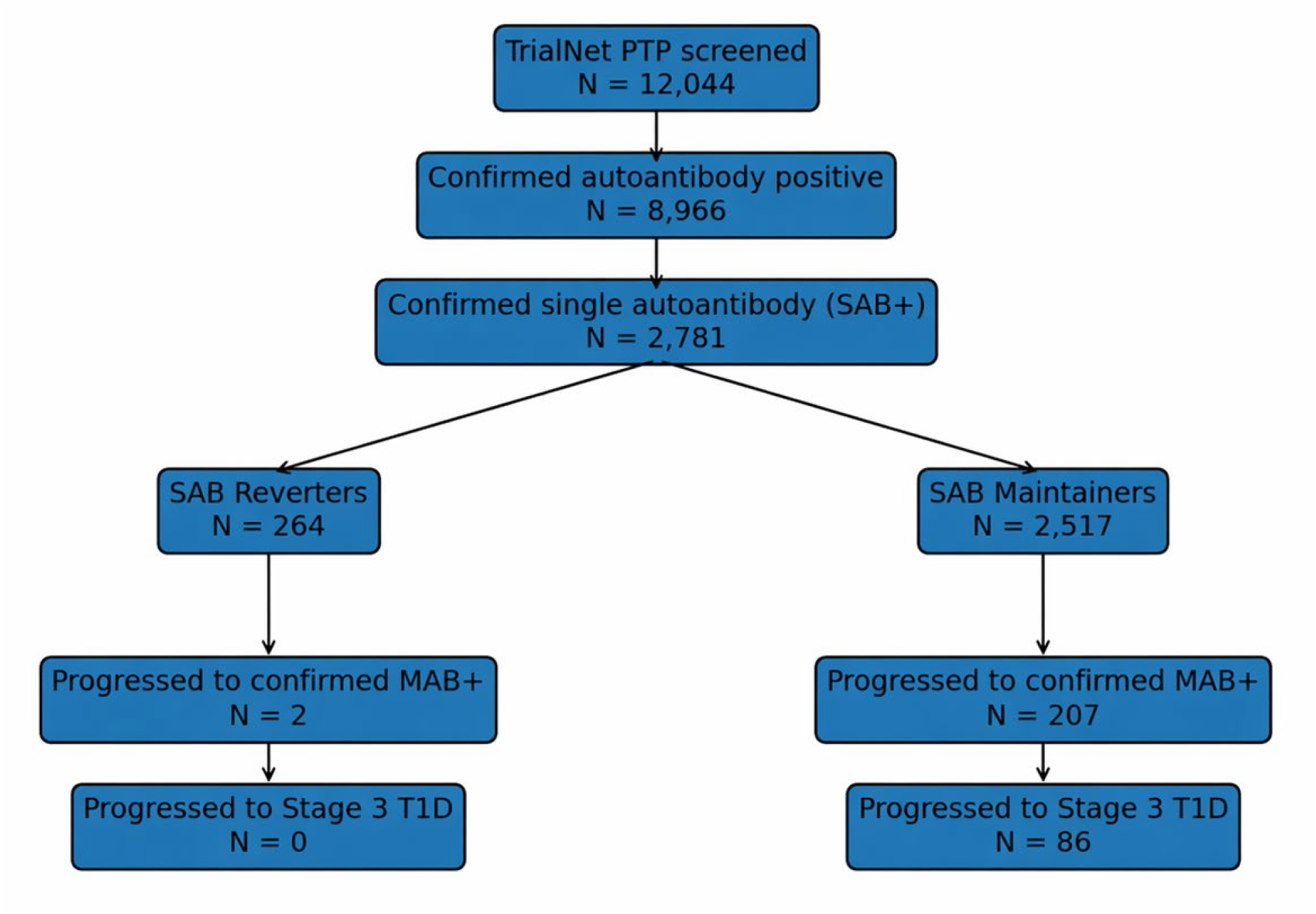
showing total number of individuals screened, confirmed for autoantibody positivity, then either reverted or maintained single antibody positivity and frequencies of progression.

TrialNet protocols for screening and confirmation have changed over time. Initially, glutamic acid decarboxylase autoantibody (GADA), insulinoma-associated 2 autoantibody (IA-2A), and insulin autoantibody (IAA) were all tested at initial screening since 2003, with reflex testing, if any positive, for islet cell autoantibodies (ICA). Between 2012 and 2019, zinc transporter 8 autoantibody (ZnT8A) was added to reflex testing. Since 2019 GADA and IAA were tested on initial screening, with reflex testing for IA-2A and ZnT8A in GADA positive, and reflex testing for IA-2A and ZnT8A, and ICA for IAA positive individuals. Because ZnT8A and ICA (and IA-2A since 2019) were only tested among people who are positive for either IAA or GADA, these antibodies are structurally absent among SAB+ participants, and hence, they were excluded from all analyses related to single autoantibody positivity or reversion. Further, since 2019, the requirement for confirmation for SAB+ was removed, Supplemental table 1.

The TNPTP protocol includes glucose monitoring visits scheduled every 6-12 months for those with MAB+, but limited periods of time included glucose monitoring for SAB+ participants. Oral glucose tolerance tests (OGTTs) were performed at these visits, with measurements of glucose and C-peptide taken at baseline and then every 30-mins for the 2 hr duration of the testing. In TrialNet and for this analysis, definitions for dysglycemia^7^ were used to define diagnostic glucose thresholds for stage 2 disease and ADA criteria were used for stage 3 T1D.^8^ Stage 3 diagnosis could also be made clinically without an OGTT with random plasma glucose ≥200 mg/dL and classic symptoms of diabetes. Glucose was measured using glucose oxidase while C-peptide and insulin were measured centrally using Tosoh immunoenzymometric assays. OGTT data were available for 83.9% of SAB maintainers and 80.7% of SAB reverters at baseline.

Metabolic indices assessed included the area under the curve (AUC) C-peptide/AUC glucose (AUC ratio) as the measure of beta cell secretion^9^ and the Matsuda index (MI) (10,000 / square root of [fasting glucose × fasting insulin (FI)] × [mean glucose × mean insulin during OGTT])^10^ as the measure of insulin sensitivity. Index60 was derived from OGTT measures using the formula: Index60=0.016*60-minute glucose-0.364*60-minute C-peptide+0.369*log fasting C-peptide (glucose in mg/dl, C-peptide in ng/ml).^11^

We assessed genetic risk and how this contributed to reversion vs. maintenance by examining HLA risk alleles and the Type 1 Diabetes Genetic Risk Score 2 (T1D GRS2), which uses 67 SNPs and accounts for interactions between 18 HLA DR-DQ haplotype combinations^12^, as well as its non-HLA components^13^. Lastly, we examined the type 2 diabetes (T2D) GRS, a polygenic risk score that is associated with development of type 2 diabetes.^14^

Additional variables of interest included time between confirmatory testing, duration of follow-up, age, sex, race and ethnicity, type of autoantibody and titer, and BMI z-score as well as method of autoantibody testing (harmonized assays vs non-harmonized such as radiobinding assays). Further, we assessed differences in time to reversion or progression.

Statistical Analysis: Comparisons were performed using t-tests and chi-square testing. Logistic and Cox regression were used for predictive modeling. Variables were selected based on previously described predictive value and/or based on univariate predictors of higher significance. In the multivariate models, adjustments for multiple comparisons were not performed given the post-hoc nature of the analysis and the reduced statistical power in certain subgroups. Time dependent Cox-regression was used to assess how SAB reversion modified risk of progression to MAB+ and to stage 3 type 1 diabetes. Cumulative incidence curves were generated and adjustments for age, sex and BMI z-score were performed.

## Results

### Comparison of SAB reverters vs maintainers

#### Baseline Characteristics

Compared to SAB+ maintainers, SAB reverters were significantly younger (**Table 1**, p <0.001). Maintainers and reverters did not differ on sex or race, but reverters were more likely to be Hispanic/Latino (p<0.05). Mean follow up duration was longer in reverters (5.75±3.97 years in reverters vs 4.34±3.66 in maintainers, p<0.001). Among both maintainers and reverters, the majority were GADA+ compared to IA2A or IAA, however, those with GADA+ were significantly less likely to revert, while those who presented with IA2A+ or IAA+ were significantly more likely to revert. We then examined Ab titers in reverters vs maintainers to determine if those with lower Ab titers may be more likely to revert. Since different assays were used in TrialNet screening over time, we evaluated titers from harmonized ([H]) and non-harmonized assays separately, which ensures consistent interpretation regardless of which laboratory ran the test^15^. Titers at screening were significantly lower among reverters for all Abs, but reversion could be observed at levels well above positivity thresholds. Finally, the presence of HLA risk genes was not significantly different between reverters and maintainers.

**Table 1:** Comparison of SAB+ reverters to maintainers.

| Parameter | SAB- Reverters<br>n=264 | SAB+ Maintainers<br>n=2517 | p-value |
|---|---|---|---|
| Mean±SD Age (years) at Initial SAB+ | 16.9±13.8 | 21.1±13.9 | <0.001 |
| Sex – Female % (n) | 59.1 (156) | 57.2 (1438) | 0.550 |
| BMI Z-score - Mean±SD at initial SAB+ (n) | 0.09±1.84 (195) | -0.09±2.05 (1975) | 0.234 |
| Race – White % (n) | 85.9 (225) | 83.4 (2084) | 0.889 |
| Ethnicity – Hispanic or Latino<br>% (n) | 16.7 (44) | 11.2 (280) | 0.012 |
| Initial Ab: GADA+ - % (n) | 55.7 (147) | 72.9 (1834) | <0.001 |
| Initial Ab: IA-2A+ - % (n) | 7.6 (20) | 2.5 (64) | <0.001 |
| Initial Ab: MIAA+ - % (n) | 36.7 (97) | 24.3 (611) | <0.001 |
| GADA(H) titer at initial testing, Median (IQR, n)<br>(Positivity Threshold 20 DK units/ml) | 38.00 (29.00-51.00, 95) | 86.00 (44.00-226.00, 1480) | <0.001 |
| IA-2A (H) Titer at initial testing, Median (IQR, n)<br>(Positivity Threshold 5 DK units/ml) | 10.00 (6.00-12.00, 6) | 25.00 (18.00-36.00, 29) | 0.002 |
| IAA Titer at initial testing, Median (IQR, n)<br>(Positivity Threshold index of ≥ 0.010) | 0.02 (0.01-0.03, 97) | 0.03 (0.02-0.06, 611) | <0.001 |
| HLA Typing % (n):<br>DR3 Only<br>DR3/DR4<br>DR4 Only<br>Neither | 29.3 (61) | 30.8 (639) | 0.513 |
|  | 10.1 (21) | 12.5 (260) |  |
|  | 31.3 (65) | 31.4 (650) |  |
|  | 29.3 (61) | 25.2 (523) |  |
| Mean±SD T1D GRS2 (n) | 11.95±2.28 (129) | 12.57±2.37 (949) | 0.005 |
| Mean±SD HLA T1D GRS2 (n) | 8.18±2.11 (129) | 8.71±2.20 (949) | 0.010 |
| Mean±SD NON-HLA T1D GRS2 – (n) | 3.80±0.80 (129) | 3.88±0.82 (949) | 0.330 |
| Mean±SD T2D Score – (n) | 0.37±0.22 (129) | 0.40±0.23 (949) | 0.244 |
| Mean±SD Total Duration of Follow-Up (years) – (n) | 5.74 ±3.77 (264) | 4.37±3.59 (2517) | <0.001 |
| Developed MAB+ % (n) | 3.4 (9) | 14.9 (376) | <0.001 |
| Developed Stage 3 T1D % (n) | 0.0 (0) | 3.4 (86) | 0.001 |
| Days between Samples 1 & 2 - Mean (STD, N) | 68.00 (49.00-103.50, 264) | 71.00 (49.00-112.00, 2517) | 0.270 |
| Days between Samples 2 & 3 - Mean (STD, N) | 98.00 (58.50-248.00, 264) | 88.00 (53.00-203.00, 2517) | 0.143 |

However, reverters had significantly lower T1D GRS2 (p=0.005, Table 1), while the T2D GRS was not different (p<0.001, Table 1).

#### Metabolic Indices and Longitudinal Outcomes

Most participants had normoglycemic OGTTs at first metabolic testing, whether they were SAB-reverters (86.4%, n=184) or SAB+ maintainers (81.0%, n=1709), p=0.103. The initial HbA1c was significantly lower in reverters than maintainers, although not clinically significant (5.03±0.33 vs 5.10±0.42, p=0.037). Similarly, mean glucose AUC was significantly lower in reverters compared to maintainers (124.72±22.85 vs 128.98±27.66 mg/dl, p=0.030). Other metabolic indices, including AUC C-peptide, AUC ratio, Index60 and the C-peptide Index were not significantly different. Matsuda Index was higher in reverters (8.29±7.97) compared to maintainers (7.47±5.79), (p=0.068), suggesting reverters may be more insulin sensitive, Supplemental Table 2.

Factors associated with maintaining SAB positivity vs. reversion:

We compared SAB reverters vs. maintainers using logistic regression models to estimate the odds ratios (ORs) for factors influencing reversion vs. maintenance. Unadjusted and adjusted models (for age, sex and BMI z-score) were evaluated.

We tested several univariate and multivariable models incorporating demographics, Ab measures, metabolic indices, and genetic risk (Table 2). For Ab measures, sufficient numbers for comparison were only available for GADA and IAA during follow-up. In univariate analyses, older age, GADA positivity, higher GADA(H) titers, and higher T1D genetic risk were associated with maintenance of SAB+, whereas Hispanic ethnicity and IAA positivity were associated with an increased likelihood of reversion. The strongest univariate predictor of SAB+ maintenance was GADA(H) titer (OR 1.017, 95% CI 1.011–1.024; p<0.001). In a stepwise multivariable logistic regression model, which included age, sex, BMI z-score, ethnicity, T1D GRS2, and GADA(H) titer, only GADA(H) titer remained independently associated with maintenance of SAB+ (OR 1.015, 95% CI 1.006–1.024; p=0.0007). The final model demonstrated moderate discrimination with an AUC of 0.728 and a likelihood ratio of χ² = 35.3, p < 0.0001. To summarize, across all analyses, SAB+ maintainers were older, were more likely to be GADA+, had higher GADA(H) titers, had higher T1D genetic risk scores, while GADA(H) titer was the only independent predictor of SAB+ persistence.

**Table 2.** Significant Predictors of Maintenance of Single Autoantibody Positivity (SAB+++)

| **Predictor** | **Univariate OR (95% CI)** | **P value** | **\*Adjusted Multivariable OR (95% CI)** | **P value** |
|---|---|---|---|---|
| Age at initial SAB+ (years) | 1.023 (1.013–1.034) | <0.001 | 1.004 (0.979–1.030) | 0.744 |
| Hispanic ethnicity | 0.382 (0.175–0.834) | 0.016 | 0.626 (0.252–1.558) | 0.295 |
| Initial GADA+ | 2.10 (1.62–2.72) | <0.001 | — | — |
| Initial IA-2A+ | 0.31 (0.19–0.53) | <0.001 | — | — |
| Initial MIAA+ | 0.57 (0.43–0.74) | <0.001 | — | — |
| GADA(H) titer | 1.017 (1.011–1.024) | <0.001 | 1.015 (1.006–1.024) | 0.0007 |
| T1D GRS2 | 1.11 (1.03–1.20) | 0.006 | 1.003 (0.881–1.142) | 0.966 |
| HLA T1D GRS2 | 1.11 (1.03–1.21) | 0.010 | — | — |

\*Adjusted for age, sex and BMIz

### Progression to MAB+

#### Baseline Characteristics

We then examined progression to confirmed MAB+ in both SAB maintainers and reverters. Only 2/264 (0.8%) SAB+ reverters confirmed MAB+ on repeat testing, while 207/2517 (8%) SAB+ maintainers confirmed MAB+ (Figures 1 and 2A). Mean (±SD) duration of follow up was 7.36 (3.68) years in SAB+ maintainers progressing to MAB+ vs 4.97 (3.36) in reverters.

**Figure 2A.**
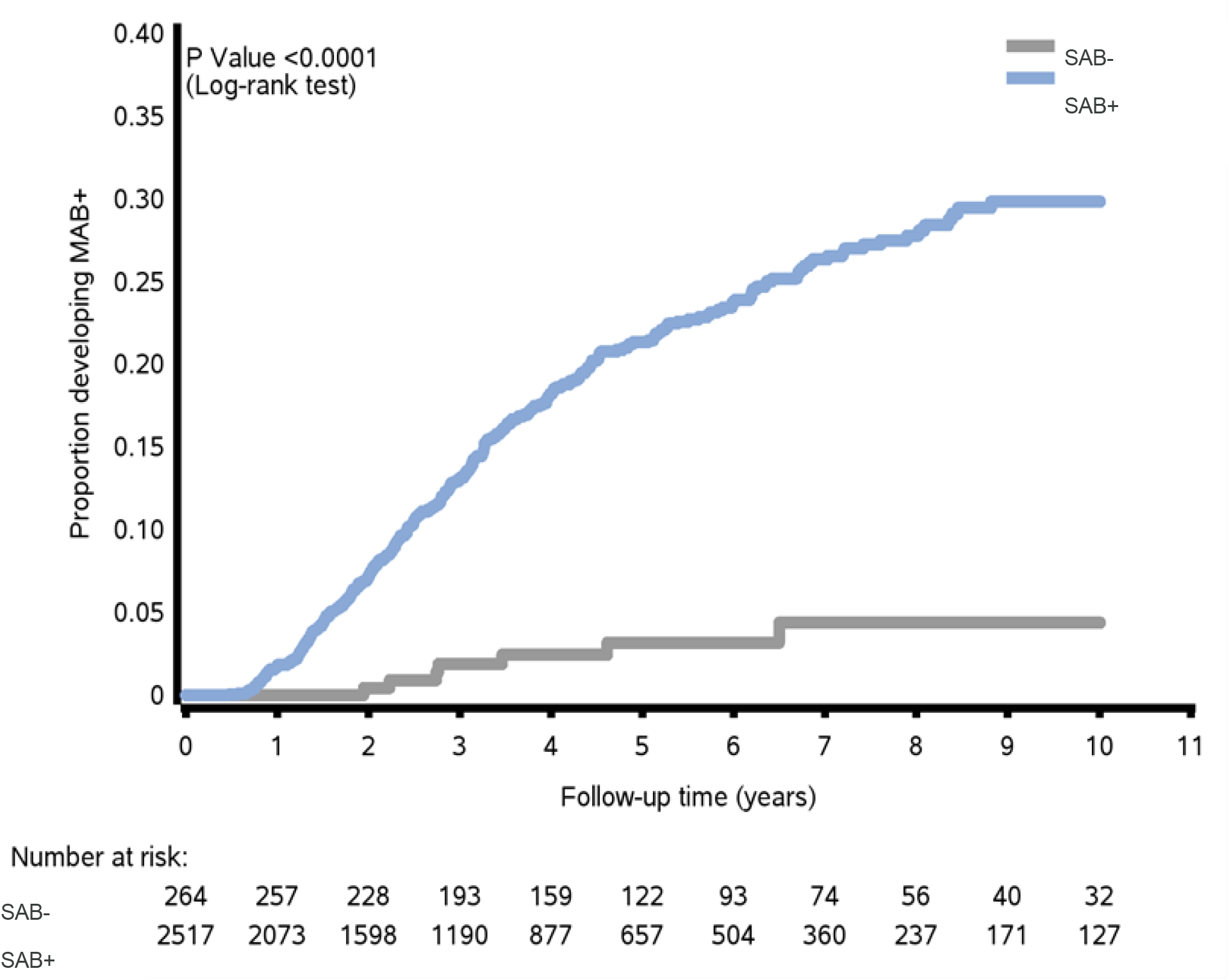
Cumulative incidence curves for progression to MAB+ by SAB status.

**Figure 2B.**
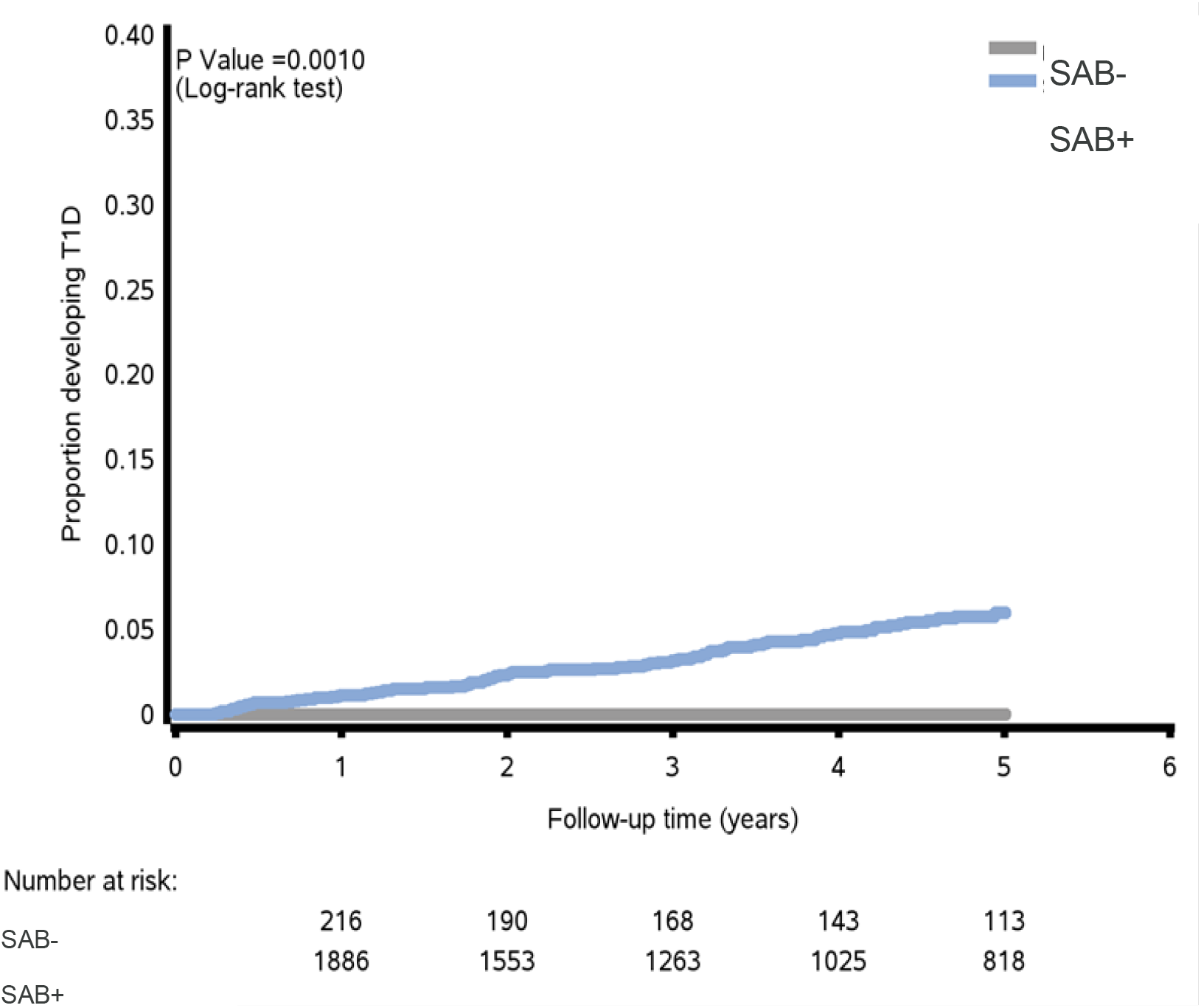
Cumulative incidence curves for progression to Stage 3 type 1 diabetes by SAB status.

Next, we examined progression to confirmed MAB+ in SAB+ maintainers only. 207 SAB+ confirmed MAB+ vs. 1535 tested positive for MAB+ during follow-up but did not confirm with repeat testing. Table 3 shows the baseline differences between the two groups. Briefly, those who did not confirm on further testing were older, more likely to be females and were more likely to be Hispanic/Latino. BMIz was also lower in non-progressors to confirmed MAB+, though not statistically significantly different. There were no differences in the Ab type that was initially positive among those who did or did not progress to MAB+. However, the median GADA (H) titer was significantly higher among those with confirmed MAB+ (189.0 [range 65.0-371.0 vs. 74 [41.0-168 .0], p<0.001). In addition, the T1D GRS2 and its HLA- and non-HLA components were significantly different between those who did and did not progress to MAB (all three p<0.01). The T2D GRS was also significantly lower in non-progressors to confirmed MAB+ (p=0.018, Table 3).

**Table 3:** Comparison of SAB+ who progressed to confirmed MAB+ vs. not.

| Parameter | SAB+ Who Did Not Progress to Confirmed MAB+<br>(n=1535) | SAB+ Progressed to Confirmed MAB+<br>(n=207) | p-value |
|---|---|---|---|
| Mean±SD Age (years) at Initial SAB+ | 21.41±13.86 | 14.12 ±12.65 | <0.001 |
| Sex – Female % (n) | 58.4 (896) | 49.8 (103) | 0.019 |
| BMI Z-score - Mean±SD at initial SAB+ (n) | -0.16±2.06 (1290) | 0.43±1.67 (189) | 0.218 |
| Race – White % (n) | 83.0 (1265) | 87.4 (181) | 0.315 |
| Ethnicity – Hispanic or Latino % (n) | 10.6 (162) | 4.9 (10) | 0.032 |
| Initial Ab: GADA+ - % (n) | 72.1 (1107) | 73.9 (153) | 0.578 |
| Initial Ab: IA-2A+ - % (n) | 2.4 (37) | 1.4 (3) | 0.387 |
| Initial Ab: IAA+ - % (n) | 25.3 (389) | 23.2 (48) | 0.505 |
| GADA(H) titer at initial testing, Median (IQR, n) | 74.00 (41.00-168.00, 911) | 189.00 (65.00-371.00, 123) | <0.001 |
| IAA Titer at initial testing, Median (IQR, n) | 0.03 (0.02-0.06, 389) | 0.03 (0.02-0.06, 48) | 0.763 |
| HLA Typing % (n):<br>DR3 Only | 30.8 (415) | 26.4 (51) | <0.001 |
| DR3/DR4 | 11.7 (158) | 19.2 (37) |  |
| DR4 Only | 31.1 (418) | 37.3 (72) |  |
| Neither | 26.4 (355) | 17.1 (33) |  |
| Mean±SD T1D GRS2 – (n) | 12.24±2.40 (644) | 13.49±2.01 (170) | <0.001 |
| Mean±SD HLA T1D GRS2 – (n) | 8.42±2.22 (644) | 9.48±1.91 (170) | <0.001 |
| Mean±SD NON-HLA T1D GRS2 –(n) | 3.83±0.82 (644) | 4.03±0.80 (170) | 0.004 |
| Mean±SD T2D Score – (n) | 0.41±0.23 (644) | 0.36±0.20 (170) | 0.018 |
| Mean±SD Duration of Follow-Up in years<br>(n) | 4.97±3.36 (1536) | 7.36±3.68 (207) | <0.001 |

#### Metabolic Indices and follow up

Of the SAB+ maintainers who were followed, 202 confirmed MAB+ while 1374 did not confirm for MAB+ on repeat testing. The majority of SAB+ who progressed to MAB+ had serial OGTT data available. Total follow-up in each group was 7.36±3.68 vs 4.78±3.41 years, respectively (p<0.001). The initial OGTT was in the normoglycemic range in both the majority of those who progressed to confirmed MAB+ (82.2%, n=166) and those who progressed to MAB+ but did not confirm (81.8%, n=1124). The initial HbA1c was similarly normal (5.06±0.28 vs. 5.07±0.32, p=0.613). While the OGTT-derived mean AUC glucose and C-peptide were similar in both groups, the AUC C-peptide, AUC ratio, Index60 and MI were significantly different, Supplemental Table 3.

#### Risk Factors for Progression to MAB+ in SAB+ maintainers

Since SAB+ maintainers demonstrated heterogeneous clinical outcomes, we next evaluated predictors of progression to confirmed MAB+ using Cox proportional hazard models, Table 5. All adjusted models included age at initial SAB+, sex, and BMI z-score. In univariate analyses, younger age at initial SAB+ was strongly associated with progression (HR 0.958, 95% CI 0.945–0.972; p<0.001). Higher T1D genetic susceptibility was also associated with increased risk of progression, including T1D GRS2 (HR 1.258, 95% CI 1.163–1.361; p<0.001), HLA T1D GRS2 (HR 1.250, 95% CI 1.150–1.359; p<0.001), and non-HLA T1D GRS2 (HR 1.339, 95% CI 1.097–1.635; p=0.004). In contrast, higher T2D genetic risk was associated with a lower likelihood of progression (HR 0.419, 95% CI 0.198–0.890; p=0.024). Participants carrying the high-risk HLA DR3/DR4 genotype were nearly twice as likely to progress (HR 1.971, 95% CI 1.346–2.885; p<0.001). Initial GADA+ was strongly associated with increased risk (HR 1.447, 95% CI 1.028–2.036; p=0.034), while higher GADA(H) titers were also associated with progression (HR 1.002, 95% CI 1.001–1.003; p<0.001). Index60 was modestly associated with increased risk (HR 1.176, 95% CI 1.006–1.374; p=0.042), whereas HbA1c was not associated with progression in adjusted univariate analyses.

Metabolic measures were significant in univariable models. Lower mean AUC C-peptide (HR 0.90, 95% CI 0.85–0.95; p<0.001), lower AUC ratio (HR 0.81, 95% CI 0.75–0.88; p<0.001), higher Index60 (HR 1.36, 95% CI 1.17–1.57; p<0.001), and higher MI (HR 1.04, 95% CI 1.02–1.06; p<0.001) were all associated with increased risk of confirmed MAB+. Several metabolic markers retained independent associations after adjustment, including higher mean glucose AUC, higher Index60, lower AUC ratio, though adjustments reduced the significance. Other measures, including mean AUC C-peptide, MI, and HbA1c were no longer significant after adjustment.

In a multivariable model which incorporated T1D GRS2, HbA1c, Hispanic ethnicity, Index60, T2D Score, and GADA(H) titer, no individual variable remained independently associated with progression to confirmed multiple autoantibody positivity. Nevertheless, the model demonstrated strong predictive performance, explaining 41.3% of the variation in progression risk and achieving a concordance statistic of 0.831. After removing GADA(H) titer from the model, none of the remaining variables were independently associated with progression to confirmed MAB+ after adjustment. HbA1c showed the strongest association but did not reach statistical significance (HR 0.16, 95% CI 0.02–1.07; P=0.059); T1D GRS2, Hispanic ethnicity, Index60, and T2D GRS were also not independently associated with progression. Nevertheless, the reduced model remained significant overall (P=0.007) and retained good discrimination (concordance statistic, 0.808), suggesting that much of the model’s predictive ability was preserved in the absence of GADA(H) titer. Collectively, these findings suggest that progression from persistent SAB+ to confirmed MAB+ is driven by the combined effects of several factors rather than a single dominant predictor, Table 4.

**Table 4:**
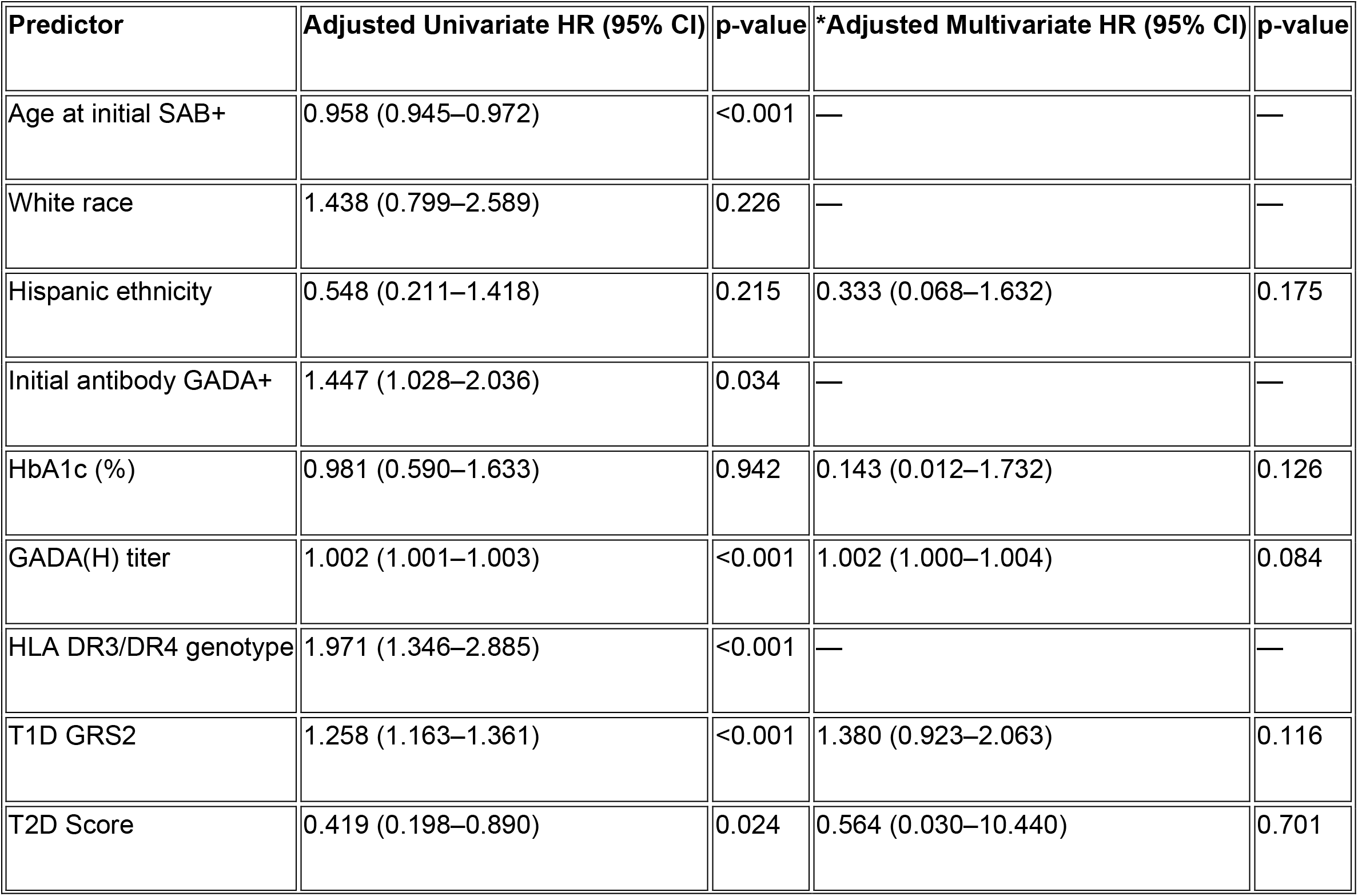
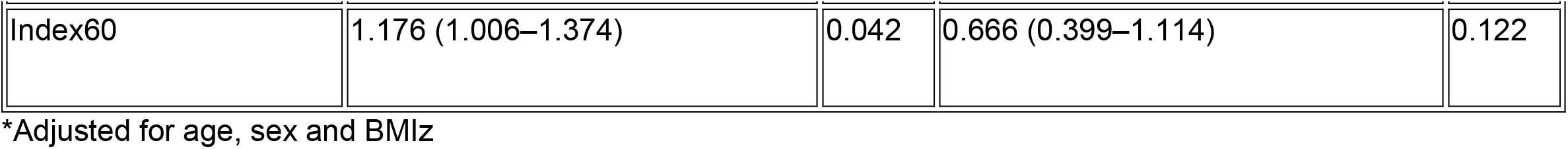
Predictors of Progression to Confirmed Multiple Autoantibody Positivity Among Participants with Persistent Single Autoantibody Positivity.

| **Predictor** | **Adjusted Univariate HR (95% CI)** | **p-value** | **\*Adjusted Multivariate HR (95% CI)** | **p-value** |
|---|---|---|---|---|
| Age at initial SAB+ | 0.958 (0.945–0.972) | <0.001 | — | — |
| White race | 1.438 (0.799–2.589) | 0.226 | — | — |
| Hispanic ethnicity | 0.548 (0.211–1.418) | 0.215 | 0.333 (0.068–1.632) | 0.175 |
| Initial antibody GADA+ | 1.447 (1.028–2.036) | 0.034 | — | — |
| HbA1c (%) | 0.981 (0.590–1.633) | 0.942 | 0.143 (0.012–1.732) | 0.126 |
| GADA(H) titer | 1.002 (1.001–1.003) | <0.001 | 1.002 (1.000–1.004) | 0.084 |
| HLA DR3/DR4 genotype | 1.971 (1.346–2.885) | <0.001 | — | — |
| T1D GRS2 | 1.258 (1.163–1.361) | <0.001 | 1.380 (0.923–2.063) | 0.116 |
| T2D Score | 0.419 (0.198–0.890) | 0.024 | 0.564 (0.030–10.440) | 0.701 |
| Index60 | 1.176 (1.006–1.374) | 0.042 | 0.666 (0.399–1.114) | 0.122 |

\*Adjusted for age, sex and BMIz

To summarize, across adjusted analyses, younger age at initial SAB+, higher initial GADA(H) titers, HLA DR3/DR4 genotype, elevated T1D GRSs, higher Index60, higher mean glucose AUC, and lower AUC ratio emerged as the most consistent independent predictors of progression from confirmed SAB+ to confirmed MAB+.

### Progression to Stage 3 type 1 diabetes

Next, we examined rates of progression among SAB reverters vs. maintainers. None of the reverters developed stage 3 type 1 diabetes despite a long follow up period vs 86 of SAB+ maintainers who developed type 1 diabetes, Figure 1 and Figure 2B.

Within the SAB+ maintainers, we next assessed factors associated with progression to stage 3 T1D (Table 5). Of those who progressed to stage 3 T1D, only 37 individuals had developed MAB+, of which only 21 individuals had confirmed MAB+. Surprisingly, 329 (18.9%) of those who did not progress to stage 3 T1D developed MAB+, of which 185 had confirmed MAB+. There were no differences in the frequency of Ab type, but median GADA(H) titer was again significantly higher in those who progressed (189.0 [109.0-441.0, vs 79.0 [43.0-207.0], p<0.001).

**Table 5:** Comparison of SAB+ who progressed to type 1 diabetes vs. not.

| Parameter | Did Not Progress to type 1 diabetes<br>(n=1743) | Progressed to type 1 diabetes<br>(n=86) | p-value |
|---|---|---|---|
| Mean±SD Age (years) at Initial SAB+ | 20.73±13.92, | 16.11 ±12.93 | 0.003 |
| Sex – Female % (n) | 57.7 (1006) | 48.8 (42) | 0.104 |
| BMI Z-score - Mean±SD at initial SAB+ (n) | -0.14±2.00 (1526) | 0.43±1.67 (73) | 0.016 |
| Race – White % (n) | 83.5 (1447) | 89.4 (76) | 0.309 |
| Ethnicity – Hispanic or Latino % (n) | 10.3 (179) | 8.1 (7) | 0.626 |
| Initial Ab: GADA+ - % (n) | 72.5 (1265) | 74.4 (64) | 0.702 |
| Initial Ab: IA-2A+ - % (n) | 2.4 (41) | 2.3 (2) | 0.988 |
| Initial Ab: IAA+ - % (n) | 24.8 (433) | 23.3 (20) | 0.742 |
| GADA(H) titer at initial testing, Median (IQR, n) | 79.00 (43.00-207.00, 1019) | 189.00 (109.00-441.00, 41) | <0.001 |
| IAA Titer at initial testing, Median (IQR, n) | 0.03 (0.02-0.07, 433) | 0.03 (0.02-0.04, 20) | 0.892 |
| HLA Typing % (n):<br>DR3 Only | 30.1 (476) | 27.5 (22) | <0.001 |
| DR3/DR4 | 12.4 (196) | 27.5 (22) |  |
| DR4 Only | 31.5 (498) | 36.3 (29) |  |
| Neither | 25.9 (409) | 8.8 (7) |  |
| Mean±SD T1D GRS2 – (n) | 12.47±2.39 (875) | 13.89±1.57 (67) | <0.001 |
| Mean±SD HLA T1D GRS2 –(n) | 8.62±2.22 (875) | 9.79±1.43 (67) | <0.001 |
| Mean±SD NON-HLA T1D GRS2 - (n) | 3.87±0.82 (875) | 4.07±0.78 (67) | 0.054 |
| Mean±SD T2D Score – (n) | 0.39±0.23 (875) | 0.45±0.21 (67) | 0.046 |
| Total Duration of Follow-Up (years) – Mean (SD, n) | 5.53 (3.60, 1744) | 2.88 (1.56, 86) | <0.001 |

Metabolic measures at baseline were significantly different, Supplemental Table 4. The initial OGTT was abnormal in 30 individuals (47.5%) who later progressed to T1D and in 258 (15.9%) of those who remained SAB+ and did not progress (p<0.001). Initial HbA1c was similarly elevated in progressors (5.36±0.65) vs. non-progressors (5.06±0.31), p<0.001. OGTT-derived AUC glucose, AUC C-peptide, AUC ratio and Index60 were significantly elevated in progressors to stage 3 T1D (p<0.0001 for all). Progression to stage 3 was associated with higher T1D GRS2 (p<0.001), HLA T1D GRS2 (p<0.001), and T2D GRS (p<0.05).

#### Risk Factors for Progression to stage 3 type 1 diabetes in SAB+ maintainers

To further define SAB+ heterogeneity, we next examined predictors of progression to stage 3 T1D among SAB+ maintainers. We used Cox proportional hazards models with adjustments for age at initial SAB+, sex, and BMI z-score.

In univariable analyses, younger age at initial SAB+ and higher BMI z-score were associated with increased risk of progression to stage 3 (age HR 0.98, 95% CI 0.96–0.99; p=0.007; BMI z-score HR 1.16, 95% CI 1.03–1.31; p=0.016). Sex was not significantly associated with progression. After adjustment, BMI z-score remained independently associated with increased risk (adjusted HR 1.16, 95% CI 1.02–1.32; p=0.023), while age and sex were no longer significant predictors, Table 6. Initial Ab type was not associated with progression to type 1 diabetes in either unadjusted or adjusted analyses. In contrast, higher initial GADA (H) titers were significantly associated with progression in univariate analysis before and after adjustments (adjusted HR 1.002 per unit, 95% CI 1.001–1.003; p=0.001).

**Table 6:** Significant Predictors of Progression to Type 1 Diabetes Among Participants with Persistent Single Autoantibody Positivity.

| **Predictor** | **Adjusted Univariate HR (95% CI)** | **p-value** | **Adjusted Multivariate Model HR (95% CI)** | **p-value** |
|---|---|---|---|---|
| Age at initial SAB+ | 0.979 (0.962–0.996) | 0.014 | — | — |
| Initial GADA(H) titer | 1.002 (1.001–1.003) | <0.001 | 1.001 (0.999–1.002) | 0.266 |
| Initial OGTT abnormal | 4.962 (3.054–8.062) | <0.001 | — | — |
| Mean glucose AUC | 1.022 (1.019–1.026) | <0.001 | — | — |
| AUC ratio | 0.541 (0.455–0.644) | <0.001 |  | — |
| Index60 | 2.540 (2.209–2.920) | <0.001 | 2.725 (1.836–4.045) | <0.001 |
| C-peptide index | 0.534 (0.310–0.920) | 0.024 | — | — |
| HbA1c (%) | 4.837 (3.602–6.495) | <0.001 | 8.212 (3.119–21.620) | <0.001 |
| HLA DR3/DR4 genotype | 2.719 (1.663–4.444) | <0.001 | — | — |
| Developed confirmed MAB+ | 1.957 (1.158–3.306) | 0.012 | — | — |
| T1D GRS2 | 1.331 (1.171–1.512) | <0.001 | 1.422 (1.189–1.700) | <0.001 |
| HLA T1D GRS2 | 1.298 (1.139–1.480) | <0.001 | — | — |
| T2D Score | 3.435 (1.252–9.427) | 0.017 | 3.592 (0.820–15.730) | 0.090 |

\*Adjusted for age, sex and BMIz

As expected, metabolic markers were among the strongest predictors of progression. Abnormal baseline OGTT status was strongly associated with progression in both unadjusted (HR 4.35, 95% CI 2.70–7.02; p<0.001) and adjusted models (adjusted HR 4.82, 95% CI 2.89–8.03; p<0.001). Higher mean AUC glucose, lower mean AUC C-peptide, lower AUC ratio, higher Index60, lower C-peptide index, and higher HbA1c were all strongly associated with increased risk in univariable analyses (p<0.001 for all). These associations remained robust after adjustment, particularly for Index60 (adjusted HR 4.44, 95% CI 3.48–5.66; p<0.001), AUC ratio (adjusted HR 0.47, 95% CI 0.39–0.57; p<0.001), mean AUC glucose, mean AUC C-peptide, and HbA1c.

Genetic susceptibility was also associated with progression. HLA DR3/DR4 genotype was associated with increased risk in univariable analysis (HR 2.65, 95% CI 1.62–4.33; p<0.001) and remained independently associated after adjustment (adjusted HR 2.64, 95% CI 1.56–4.46; p<0.001). T1D genetic risk scores demonstrated consistent and strong associations across models. Higher T1D GRS2 was associated with progression in both unadjusted (HR 1.33, 95% CI 1.17–1.52; p<0.001) and adjusted analyses (adjusted HR 1.40, 95% CI 1.22–1.62; p<0.001). The predictive contribution of T1D GRS2 was largely attributable to its HLA component. HLA GRS2 was strongly associated with T1D progression (adjusted HR 1.36, 95% CI 1.18–1.57; *P*<0.001), whereas the non-HLA component alone was not significantly associated with progression (adjusted HR 1.29, 95% CI 0.94–1.76; *P*=0.115). When the HLA and non-HLA components were modeled together, HLA GRS2 remained independently associated with progression (adjusted HR 1.38, 95% CI 1.19–1.60; *P*<0.001), whereas the association with non-HLA GRS2 remained nonsignificant (adjusted HR 1.35, 95% CI 0.97–1.88; *P*=0.078). Further, the addition of the non-HLA component to HLA GRS2 provided little improvement in model discrimination (adjusted c-statistic, 0.701 vs. 0.704). Lastly, T2D GRS was associated with significantly increased progression, with an adjusted HR of 3.45 (1.252-9.427; p=0.017).

In a multivariable model, T1D GRS2, HbA1c, and Index60 remained independently associated with progression to stage 3 T1D, whereas GADA(H) titer and T2D GRS were no longer significant. The model had good discrimination, with a c-statistic of 0.829 and a 5-year ROC AUC of 0.815 and explained 26.49% of the variation in time to T1D. In the same model, HbA1c% (HR 8.212, 95% CI 3.119–21.620; p<0.001) and Index60 (HR 2.725, 95% CI 1.836–4.045; p<0.001) were also significant predictors, Table 6. While in a prediction model that excluded GADA and that incorporated T1D GRS2, HbA1c, Index60, and the T2D genetic score, the model demonstrated similar discrimination for progression to T1D (adjusted c-statistic, 0.817; 5-year ROC AUC, 0.812). Each component remained independently associated with T1D progression after adjustment for age, sex, and BMI z-score (T1D GRS2: HR 1.37 [95% CI 1.19–1.57]; HbA1c: HR 4.66 [2.07–10.51]; Index60: HR 2.72 [2.00–3.70]; T2D score: HR 3.63 [1.13–11.65]).

In summary, among SAB+ maintainers, progression to stage 3 T1D was most strongly and consistently predicted by metabolic dysfunction and increased genetic susceptibility to T1D.

## Discussion

In this longitudinal analysis of participants in the TrialNet PTP study of SAB individuals, we showed that SAB reverters exhibit a low-risk phenotype characterized by lack of GADA positivity, lower Ab titers, younger age, reduced genetic susceptibility, normo-glycemia, and absence of progression to stage 3 T1D during a mean follow-up exceeding five years. Only GADA titers remained significantly associated with autoantibody maintenance vs. reversion in a multivariable model. Similarly, among SAB+ maintainers, progression to MAB+ and later stage 3 disease may reflect biologically distinct processes from SAB+ maintainers who do not progress. Our analyses reinforce that early risk stratification in T1D requires consideration of dynamic autoantibody changes and autoantibody titer, rather than reliance on Ab number alone. These findings confirm and extend prior observations by providing a comprehensive characterization of SAB reversion in a cross-sectional cohort of children and adults who are relatives of people with T1D. This striking separation in outcomes supports the interpretation that reversion represents a biologically meaningful alteration in disease trajectory rather than transient assay variability due to our definition of SAB+ after confirmation occurred, a concept previously suggested by early reports of fluctuating islet autoimmunity in multiple autoantibody relatives of individuals with T1D from the TrialNet cohort.^5^

This study was designed to examine early islet autoimmunity as a dynamic process. By jointly evaluating individuals who reverted and those who maintained SAB+ and subsequently progressed, we sought to define complementary phenotypes that together characterize heterogeneity at the earliest stages of T1D. Reversion and persistence were therefore hypothesized as having opposing trajectories, with distinct implications for downstream immune and metabolic risk. Prior studies from the Finnish DIPP and DAISY cohorts reported that up to 40-50% of individuals with SAB positivity may not have antibody persistence, particularly early in life, and that reversion is associated with reduced diabetes risk; this is complicated slightly by the definition of antibody positivity not requiring a confirmatory assay, increasing the overall rates of Ab loss in these reports compared to this study.^3, 4^ Similarly, the TEDDY study demonstrated that single autoantibody reversion was associated with a markedly lower rate of progression to stage 3 T1D.^1^ Our findings are consistent with these reports.^3, 16^

Individuals who were GADA-positive were significantly less likely to revert, while those who were IAA or IA-2A positive first were more likely to revert, and quantitative titers were substantially lower. Across all predictive models, GADA(H) titer emerged as a dominant determinant of SAB persistence versus reversion, outperforming other variables. GADA+ were also very unlikely to revert in our previous study of reversion among those with MAB+.^5^ Of note, GADA is commonly associated with older age^17^, which may explain why reversion is associated with younger age in univariate models; the maintenance of GADA and not age in multivariate models also speaks to this possibility. These findings also align with prior analyses demonstrating that among GADA positive individuals, higher GADA titers are associated with more rapid progression to MAB positivity in the TEDDY study^18^ and reinforce the importance of incorporating quantitative Ab measures into early risk stratification and disease staging.

Genetic susceptibility further differentiated reverters from maintainers. A lower overall T1D GRS, particularly HLA-based scores, were consistently associated with reversion, suggesting that individuals with lower inherited risk may be more capable of limiting autoimmunity. This observation is concordant with prior findings from TrialNet, DAISY and TEDDY linking HLA DR3/DR4 and higher composite genetic risk scores to persistent autoimmunity and disease progression.^1, 4, 19, 20^ Although the frequencies of HLA-DR3 and HLA-DR4 did not differ significantly between reverters and maintainers, there were differences in the T1D GRS, HLA-T1D GRS2 and non-HLA-T1D GRS. The greater discrimination provided by these scores may reflect their incorporation of a broader range of HLA and non-HLA susceptibility variants, suggesting that genetic determinants beyond HLA-DR3 and HLA-DR4 may influence whether autoimmunity persists or resolves. Further, the T2D GRS also showed differences suggesting an influence on some of the later transitions, consistent with previous data from TrialNet on *TCF7L2* variants and T2D GRS^21, 22^.

Metabolic differences between reverters and maintainers were modest and largely within the normal range, consistent with the early disease stage. Reverters exhibited slightly lower HbA1c and glucose AUC and trends toward greater insulin sensitivity. While these differences are unlikely to be clinically meaningful in isolation, they may reflect preserved metabolic reserve accompanying reduced immune burden.

Among SAB+ maintainers, we observed marked heterogeneity in progression pathways. While the multivariate model demonstrated strong overall predictive performance, no single variable independently predicted progression to confirmed MAB+ after adjustment for other risk factors. Notably, T1D GRS2 and GADA(H) titer, both showed trends toward increased risk, suggesting that genetic susceptibility remains biologically relevant in the development of additional autoantibodies. This is consistent with prior TrialNet and TEDDY reports linking epitope spreading to genetic susceptibility.^1, 16^ However, the loss of statistical significance after adjustment suggests possible collinearity among predictors, or a true multifactorial process where several moderate predictors jointly contribute risk. In contrast, progression to stage 3 T1D among SAB+ was most strongly predicted by metabolic dysfunction, including an abnormal baseline OGTT, elevated Index60, reduced C-peptide measures, and higher HbA1c. These findings are consistent with prior TrialNet data showing metabolic deterioration to be the dominant predictor of clinical disease once autoimmunity is established.^23^

Further, the GADA(H) titer emerged as a dominant independent predictor in several models. It is speculated that as β-cell destruction begins and continues, more GAD is released; hence GADA titers increase.^24^ Alternatively, this may reflect T cell intra-epitope spread rather than increased exposure to antigen. The attenuation of the T1D GRS2 association after adjustment further suggests that genetic risk may influence persistence primarily through its relationship with the autoimmune response rather than through an independent effect. Thus, baseline GADA titer appears to be a stronger predictor of subsequent persistence of autoantibody positivity than demographic characteristics or genetic risk measures.

Interestingly, only a minority of SAB+ maintainers who progressed to stage 3 T1D ever confirmed MAB+. Similar heterogeneity has been reported in prior TrialNet and DAISY analyses^4, 16, 25^, emphasizing that autoantibody number alone is an incomplete surrogate for disease risk. Our data also suggests that persistent SAB+ are a heterogeneous group. While many do not progress, those who progress to T1D are characterized by higher T1D genetic susceptibility and early evidence of dysglycemia and β-cell dysfunction. This suggests that risk stratification within the SAB+ population may be possible using a combination of genetic and metabolic markers, potentially identifying individuals who warrant closer monitoring despite not meeting criteria for multiple autoantibody positivity. Lastly, why the T2D GRS in SAB+ maintainers was associated with higher risk of progression to stage 3 but lower risk of progression to MAB+ is unclear and warrants further analysis.

Strengths of this study include the large, well-characterized TrialNet cohort, long-term follow-up, and integration of several markers. Limitations include the cross-sectional observational design and differences in follow-up duration between groups, differences in autoantibody assays used over time, and changes in screening protocols used in TrialNet. It is also unknown whether our findings would be generalizable to ZnT8 and ICA, which were not examined in sufficient numbers to make conclusions, nor whether ability to assess in a larger cohort of single IA2A+ individuals would change the result. To overcome some of these issues, we used a confirmation status for the same autoantibody and used harmonized autoantibody assay data for titers when available. Lastly, comparisons to individuals who remain persistently autoantibody negative would be ideal; however, systematic longitudinal follow-up for T1D progression is lacking in the always-negative at risk population since current protocols do not allow for their follow up, precluding a reliable comparison.

Our findings have direct implications for screening, monitoring, disease staging and prevention trial design. Individuals with confirmed SAB who subsequently revert represent a group with very low short- to intermediate-term risk and may not require intensive metabolic surveillance or immunomodulatory intervention. Conversely, among SAB+ maintainers, quantitative autoantibody titers and genetic risk scores identify individuals at increased risk for immune progression, while metabolic indices continue to be essential for identifying those at greater risk for approaching stage 3 disease. Further, while the progression to additional autoantibodies appears to be multifactorial without a single predictor emerging in a multivariate prediction model, progression to clinical diabetes appeared driven by identifiable genetic and metabolic pathways. Thus, incorporation of these measures into early-stage risk algorithms could improve trial development, reduce participant burden, and enable more personalized risk assessment and potential intervention.

In conclusion, reversion of SAB positivity identifies a low-risk phenotype characterized by reduced type 1 diabetes genetic susceptibility and absence of progression to stage 3 type 1 diabetes. These findings refine our understanding of early type 1 diabetes heterogeneity. Future studies should focus on elucidating the immunologic and environmental mechanisms underlying reversion, with the goal of leveraging these protective pathways to inform prevention strategies and early intervention.

## Funding and Acknowledgement

The Type 1 Diabetes TrialNet Study Group is a clinical trials network currently funded by the National Institutes of Health (NIH) through the National Institute of Diabetes and Digestive and Kidney Diseases, the National Institute of Allergy and Infectious Diseases, and The Eunice Kennedy Shriver National Institute of Child Health and Human Development, through the cooperative agreements U01 DK061010, U01 DK061034, U01 DK061042, U01 DK061058, U01 DK085461, U01 DK085465, U01 DK085466, U01 DK085476, U01 DK085499, U01 DK085509, U01 DK103180, U01 DK103153, U01 DK103266, U01 DK103282, U01 DK106984, U01 DK106994, U01 DK107013, U01 DK107014, U01 DK106993, UC4 DK117009, and Breakthrough T1D (formerly JDRF). Through acceptance of this federal funding, NIH has been given a right to make this manuscript publicly available in PubMed Central upon the Official Date of Publication, as defined by NIH. The contents of this Article are solely the responsibility of the authors and do not necessarily represent the official views of the NIH or the Breakthrough T1D. CS: The Leona M. and Harry B Helmsley Charitable Trust, G2402-08189. MJR: Funding for this work: R01-DK-121843 and R56-DK-121843

## Data Availability

Data will be deposited in a public repository upon publication of the paper.

## Authors’ relationships and activities

Authors report no duality of interest.

## Contribution statement

HMI conceptualized the study, interpreted the data and wrote the manuscript. DDC performed the statistical analysis and contributed to the writing of the manuscript. BN, IL, MA, LJ, EKS, MR, KH, JK and JS contributed to the discussion and the writing of the manuscript.

## References

1. Vehik K, Lynch KF, Schatz DA, Akolkar B, Hagopian W, Rewers M, et al. Reversion of beta-Cell Autoimmunity Changes Risk of Type 1 Diabetes: TEDDY Study. Diabetes Care. 2016;39(9):1535–42. PMID: 27311490.

2. Ziegler AG, Rewers M, Simell O, Simell T, Lempainen J, Steck A, et al. Seroconversion to multiple islet autoantibodies and risk of progression to diabetes in children. JAMA. 2013;309(23):2473–9. PMID: 23780460.

3. Kimpimaki T, Kulmala P, Savola K, Kupila A, Korhonen S, Simell T, et al. Natural history of beta-cell autoimmunity in young children with increased genetic susceptibility to type 1 diabetes recruited from the general population. J Clin Endocrinol Metab. 2002;87(10):4572–9. PMID: 12364437.

4. Spencer KM, Tarn A, Dean BM, Lister J, Bottazzo GF. Fluctuating islet-cell autoimmunity in unaffected relatives of patients with insulin-dependent diabetes. Lancet. 1984;1(8380):764–6. PMID: 6143085.

5. So M, O’Rourke C, Bahnson HT, Greenbaum CJ, Speake C. Autoantibody Reversion: Changing Risk Categories in Multiple-Autoantibody-Positive Individuals. Diabetes Care. 2020;43(4):913–7. PMID: 32019856.

6. University of South F. TrialNet Pathway to Prevention of T1D. ClinicalTrialsgov. 2025.

7. Skyler JS, Greenbaum CJ, Lachin JM, Leschek E, Rafkin-Mervis L, Savage P, et al. Type 1 Diabetes TrialNet--an international collaborative clinical trials network. Ann N Y Acad Sci. 2008;1150:14–24. PMID: 19120262.

8. 8. American Diabetes Association Professional Practice Committee for D. 2. Diagnosis and Classification of Diabetes: Standards of Care in Diabetes-2026. Diabetes Care. 2026;49(Supplement_1):S27–S49. PMID: 41358893.

9. Tura A, Kautzky-Willer A, Pacini G. Insulinogenic indices from insulin and C-peptide: comparison of beta-cell function from OGTT and IVGTT. Diabetes Res Clin Pract. 2006;72(3):298–301. PMID: 16325298.

10. Matsuda M, DeFronzo RA. Insulin sensitivity indices obtained from oral glucose tolerance testing: comparison with the euglycemic insulin clamp. Diabetes Care. 1999;22(9):1462–70. PMID: 10480510.

11. Sosenko JM, Skyler JS, DiMeglio LA, Beam CA, Krischer JP, Greenbaum CJ, et al. A new approach for diagnosing type 1 diabetes in autoantibody-positive individuals based on prediction and natural history. Diabetes Care. 2015;38(2):271–6. PMID: 25519451.

12. Sharp SA, Rich SS, Wood AR, Jones SE, Beaumont RN, Harrison JW, et al. Development and Standardization of an Improved Type 1 Diabetes Genetic Risk Score for Use in Newborn Screening and Incident Diagnosis. Diabetes Care. 2019;42(2):200–7. PMID: 30655379.

13. You L, Parikh HM, Triolo TM, Ferrat LA, Templeman EL, Oram RA, et al. Genetic Predictors of Response to Oral Insulin for Type 1 Diabetes Prevention. Diabetes Care. 2026;49(2):344–51. PMID: 41364459.

14. Guo B, Cai Y, Kim D, Smit RAJ, Wang Z, Iyer KR, et al. Polygenic risk score for type 2 diabetes shows context-dependent effects across populations. Nat Commun. 2025;16(1):8632. PMID: 41034193.

15. Bonifacio E, Yu L, Williams AK, Eisenbarth GS, Bingley PJ, Marcovina SM, et al. Harmonization of glutamic acid decarboxylase and islet antigen-2 autoantibody assays for national institute of diabetes and digestive and kidney diseases consortia. J Clin Endocrinol Metab. 2010;95(7):3360–7. PMID: 20444913.

16. Barker JM, Barriga KJ, Yu L, Miao D, Erlich HA, Norris JM, et al. Prediction of autoantibody positivity and progression to type 1 diabetes: Diabetes Autoimmunity Study in the Young (DAISY). J Clin Endocrinol Metab. 2004;89(8):3896–902. PMID: 15292324.

17. Buzzetti R, Di Pietro S, Giaccari A, Petrone A, Locatelli M, Suraci C, et al. High titer of autoantibodies to GAD identifies a specific phenotype of adult-onset autoimmune diabetes. Diabetes Care. 2007;30(4):932–8. PMID: 17392553.

18. You L, Salami F, Tamura R, Torn C, Vehik K, Hagopian WA, et al. Predictors of Transitions From GADA as the Initial Autoantibody to Multiple Autoantibodies of Type 1 Diabetes in Children at Risk by a Dynamic Prediction Model. Pediatr Diabetes. 2025;2025:8845330. PMID: 40994736.

19. Redondo MJ, Geyer S, Steck AK, Sharp S, Wentworth JM, Weedon MN, et al. A Type 1 Diabetes Genetic Risk Score Predicts Progression of Islet Autoimmunity and Development of Type 1 Diabetes in Individuals at Risk. Diabetes Care. 2018;41(9):1887–94. PMID: 30002199.

20. Steck AK, Parikh HM, Triolo TM, Ferrat L, You L, Gottlieb PA, et al. Genetic Risk and Transition Through Preclinical Stages of Type 1 Diabetes. J Clin Endocrinol Metab. 2026;111(2):e493–e9. PMID: 40632818.

21. Redondo MJ, Geyer S, Steck AK, Sosenko J, Anderson M, Antinozzi P, et al. TCF7L2 Genetic Variants Contribute to Phenotypic Heterogeneity of Type 1 Diabetes. Diabetes Care. 2018;41(2):311–7. PMID: 29025879.

22. Redondo MJ, Steck AK, Sosenko J, Anderson M, Antinozzi P, Michels A, et al. Transcription Factor 7-Like 2 (TCF7L2) Gene Polymorphism and Progression From Single to Multiple Autoantibody Positivity in Individuals at Risk for Type 1 Diabetes. Diabetes Care. 2018;41(12):2480–6. PMID: 30275285.

23. Jacobsen LM, Felton JL, Nathan BM, Speake C, Krischer J, Herold KC. Type 1 Diabetes TrialNet: Leading the Charge in Disease Prediction, Prevention, and Immunotherapeutic Mechanistic Understanding. Diabetes Care. 2025;48(7):1112–24. PMID: 40272284.

24. Keshavarzi E, Noveiry BB, Rezaei N. The relationship between GAD65 autoantibody and the risk of T1DM onset. J Diabetes Metab Disord. 2022;21(2):1935–42. PMID: 36404832.

25. Redondo MJ, Sosenko J, Libman I, McVean JJF, Tosur M, Atkinson MA, et al. Single Islet Autoantibody at Diagnosis of Clinical Type 1 Diabetes is Associated With Older Age and Insulin Resistance. J Clin Endocrinol Metab. 2020;105(5):1629–40. PMID: 31867614.

