## Supplemental tables for "Risk Profiles and Outcomes of Single Islet Autoantibody Reversion, Persistence, and Progression in the TrialNet Pathway to Prevention Study"

**Supplemental Table 1 showing TrialNet Screening protocols over the years:**

| **Timeline** | **Screening/Rescreening Samples** | **Confirmatory Samples (for those 1 Ab+ at Screen/Rescreen)** |
| --- | --- | --- |
| **Study Start through 08JAN2012** | 1. Measure GAD65A, ICA512A/IA-2A, mIAA    a) If one or more positive autoantibodies, measure ICA | Measure all 4 autoantibodies (GAD65A, ICA512A/IA-2A, mIAA, ICA) |
| **09JAN2012 through [08APR2019-01AUG2019]*** | 2. Measure GAD65A, IA-2A, mIAA    a) If one or more positive autoantibodies, measure ZnT8A and ICA | Measure all 5 autoantibodies (GAD65A, IA-2A, mIAA, ZnT8A, ICA) |
| **[08APR2019-01AUG2019]* to present** | Standard algorithm:   3. Measure GAD65A and mIAA    a) If positive for GAD65A, measure IA-2A & ZnT8A    b) If positive for mIAA, measure IA-2A, ZnT8A, and ICA     Participants who tested positive for one or more Abs outside TrialNet:   4. Measure all 5 autoantibodies | Confirmatory testing for 1Ab+ individuals was eliminated. |

*Implementation dates for protocol changes varied slightly by clinical center.

**Supplemental Table 2: Metabolic Differences between Reverters and Maintainers**

|  | | **Participants whose Initial Two AB+ Tests were SAB+ (Same AB) and whose Next Test(s) was/were:** | |  |
| --- | --- | --- | --- | --- |
| **Parameter** |  | **AB-/AB- (ABs Same)** | **Also SAB+ (All 3 the Same AB)** | **p-value** |
| Initial OGTT Outcome - % (N) | Abnormal | 12.7 (27) | 16.5 (348) | 0.103 |
|  | Clinical Alert | 0.9 (2) | 2.6 (54) |  |
|  | Normal | 86.4 (184) | 81.0 (1709) |  |
| Mean Glucose AUC - Mean (STD, N) |  | 124.72 (22.85, 213) | 128.98 (27.66, 2111) | 0.030 |
| Mean C-peptide AUC - Mean (STD, N) |  | 6.53 (2.92, 213) | 6.76 (3.07, 2111) | 0.301 |
| AUC Ratio - Mean (STD, N) |  | 5.25 (2.08, 213) | 5.31 (2.23, 2111) | 0.692 |
| Index60 - Mean (STD, N) |  | -0.46 (1.12, 213) | -0.45 (1.27, 2111) | 0.923 |
| Matsuda Index - Mean (STD, N) |  | 8.29 (7.97, 199) | 7.47 (5.79, 2002) | 0.068 |
| C-peptide Index - Mean (STD, N) |  | 0.11 (0.11, 213) | 0.09 (0.45, 2110) | 0.530 |
| Initial HbA1c - Mean (STD, N) |  | 5.03 (0.33, 216) | 5.10 (0.42, 2153) | 0.037 |

**Supplemental Table 3: Metabolic Differences between SAB+ Maintainers who progress to confirmed MAB+ vs non-confirmed.**

|  | | **Participants whose Initial Three AB+ Tests were SAB+ (Same AB) And Who** | |  |
| --- | --- | --- | --- | --- |
| **Parameter** |  | **Progressed to Confirmed MAB+** | **Did Not Progress to Confirmed MAB+** | **p-value** |
| Initial OGTT Outcome - % (N) | Abnormal | 16.3 (33) | 16.9 (232) | 0.963 |
|  | Clinical Alert | 1.5 (3) | 1.3 (18) |  |
|  | Normal | 82.2 (166) | 81.8 (1124) |  |
| Mean Glucose AUC - Mean (STD, N) |  | 128.13 (21.47, 202) | 127.24 (23.60, 1374) | 0.613 |
| Mean C-peptide AUC - Mean (STD, N) |  | 6.01 (3.63, 202) | 6.82 (2.93, 1374) | <0.001 |
| AUC Ratio - Mean (STD, N) |  | 4.65 (2.28, 202) | 5.40 (2.14, 1374) | <0.001 |
| Index60 - Mean (STD, N) |  | -0.21 (1.34, 202) | -0.52 (1.17, 1374) | <0.001 |
| Matsuda Index - Mean (STD, N) |  | 8.98 (6.64, 190) | 7.38 (5.75, 1311) | <0.001 |
| C-peptide Index - Mean (STD, N) |  | 0.08 (0.15, 202) | 0.10 (0.22, 1374) | 0.189 |
| Initial HbA1c - Mean (STD, N) |  | 5.06 (0.28, 202) | 5.07 (0.32, 1392) | 0.613 |

**Supplemental Table 4: Metabolic Differences between SAB+ Maintainers who progress to T1D vs not.**

|  | | **Participants whose Initial Three AB+ Tests were SAB+ (Same AB) And Who** | |  |
| --- | --- | --- | --- | --- |
| **Parameter** |  | **Progressed to T1D** | **Did Not Progress to T1D** | **p-value** |
| Initial OGTT Outcome - % (N) | Abnormal | 37.5 (30) | 15.9 (258) | <0.001 |
|  | Clinical Alert | 15.0 (12) | 1.2 (19) |  |
|  | Normal | 47.5 (38) | 82.9 (1346) |  |
| Mean Glucose AUC - Mean (STD, N) |  | 162.21 (51.40, 80) | 126.74 (23.32, 1623) | <0.001 |
| Mean C-peptide AUC - Mean (STD, N) |  | 5.44 (3.08, 80) | 6.71 (2.98, 1623) | <0.001 |
| AUC Ratio - Mean (STD, N) |  | 3.57 (2.05, 80) | 5.32 (2.13, 1623) | <0.001 |
| Index60 - Mean (STD, N) |  | 0.88 (1.59, 80) | -0.50 (1.18, 1623) | <0.001 |
| Matsuda Index - Mean (STD, N) |  | 8.14 (5.99, 74) | 7.60 (5.93, 1542) | 0.447 |
| C-peptide Index - Mean (STD, N) |  | 0.05 (0.04, 80) | 0.10 (0.22, 1623) | 0.060 |
| Initial HbA1c - Mean (STD, N) |  | 5.36 (0.65, 82) | 5.06 (0.31, 1636) | <0.001 |
